# De novo variants in the USP8 WW-like autoinhibitory domain cause a neurodevelopmental disorder through increased deubiquitinase activity

**DOI:** 10.64898/2026.12.20.26370720

**Authors:** Rocio Rius, Marsya Y. Nurrachma, Adwoa A. Sey, Cassandra Gray, Keijun Kakihara, Yusuke Takehara, Rina Aoki, Kei Moritsugu, Masayuki Komada, Lyndon Gallacher, Michelle de Silva, Chloe Cunningham, Kung-Ting Kao, Edward Formaini, Matthew J. Welland, Ellenore M. Martin, The Australian Undiagnosed Diseases Network (UDN-Aus), Andrew P. Fennell, Martyn Bullock, Roderick Clifton-Bligh, Cas Simons, John Christodoulou, Toshiaki Fukushima, Tiong Y. Tan

**Author notes:** These authors contributed equally to this work (Rocio Rius, Marsya Y. Nurrachma). Corresponding authors: Toshiaki Fukushima and Tiong Y. Tan.

## Abstract

*USP8* encodes a ubiquitin-specific protease involved in the regulation of protein ubiquitination, endosomal trafficking, and cellular signalling. USP8 activity is regulated in part by intramolecular interaction between an autoinhibitory WW-like domain and the catalytic domain. Somatic *USP8* variants are a recognised driver of Cushing disease in pituitary corticotroph tumours, but the contribution of missense germline *USP8* variants to neurodevelopmental disorders remains incompletely defined.

We investigated two unrelated individuals with neurodevelopmental disorders and *de novo* monoallelic missense variants in the WW-like domain of *USP8*, identified by trio-based exome, short-read genome, or long-read genome sequencing. Both variants localised to a regulatory region involved in intramolecular autoinhibition of the catalytic domain. Functional analysis demonstrated increased deubiquitinating enzyme activity in an Ub-AMC assay, and reduced intramolecular interaction between the WW-like and catalytic domains as measured by FRET. Both variants also reduced the ubiquitination of endogenous EGFR, a physiological USP8 substrate. Unlike the tested Cushing disease somatic variants in the 14-3-3-binding motif, which abolished 14-3-3 binding, p.(Tyr668Ser) preserved binding and p.(Lys657Glu) reduced it only partially.

These data suggest a domain-specific molecular mechanism in which disruption of WW-like domain-mediated autoinhibition dysregulates USP8 activity, expanding the spectrum of germline USP8-associated disease and highlighting USP8 dysregulation as a mechanism in human neurodevelopmental disorders.

## 1. Introduction

*USP8* encodes ubiquitin-specific protease 8, a deubiquitinating enzyme involved in protein trafficking, receptor signalling, and cellular homeostasis. USP8 regulates the stability of key substrates such as EGFR, Notch1, β-catenin, and others, impacting diverse biological processes including cell proliferation, immune responses, and tumorigenesis (Dufner and Knobeloch 2019; Shin et al. 2020; Tang et al. 2023; Endo et al. 2024). *USP8* has established relevance to human disease through somatic variants in pituitary corticotroph tumours, where gain-of-function mutations cause Cushing disease (CD). These pathogenic variants cluster in the 14-3-3 binding motif (14-3-3BM) and lead to constitutive activation of USP8 (Reincke et al. 2015; Ma et al. 2015; Perez-Rivas et al. 2015). These pathogenic variants promote adrenocorticotropic hormone (ACTH) hypersecretion, at least in part through enhanced EGFR signalling, and are present in approximately 30–60% of CD cases (Perez-Rivas et al. 2025). In contrast, the role of germline *USP8* variation in human disease is less clearly defined. Recent reports of *de novo* germline variants suggest a role in multisystemic disease with features beyond CD, presenting as a severe, multiorgan syndrome with neurodevelopmental delay (Cohen et al. 2019; Sakamoto et al. 2024). However, the phenotypic consequences of constitutional *USP8* dysregulation are still incompletely understood.

*USP8* contains an N-terminal microtubule-interacting and transport (MIT) domain, a rhodanese domain, several protein-interaction motifs, and a C-terminal catalytic USP domain (Kakihara et al. 2021; Caba et al. 2024). Its deubiquitinase activity is controlled by an intramolecular autoinhibitory mechanism mediated by a WW-like domain located upstream of the catalytic domain. The WW-like domain interacts with the catalytic domain and limits access of ubiquitin to the catalytic pocket, thus maintaining USP8 in a low-activity state (Kakihara et al. 2021; Caba et al. 2024). This autoinhibitory interaction is further stabilised by binding of 14-3-3 proteins to a conserved 14-3-3-binding motif, thus constraining USP8 catalytic activity (Mizuno et al. 2007; Kakihara et al. 2021; Caba et al. 2024). Disruption of this regulatory interaction is predicted to alter USP8 activity and downstream ubiquitin-dependent signalling (Reincke et al. 2015; Petukhova et al. 2024). Disease-associated variation within this regulatory region therefore provides a plausible mechanism for altered USP8 activity.

Here, we report two unrelated individuals with a distinctive neurodevelopmental disorder harbouring heterozygous *de novo* missense variants in the USP8 WW-like domain: p.(Tyr668Ser) and p.(Lys657Glu). We show that these variants affect a regulatory domain involved in intramolecular autoinhibition and provide functional evidence that they disrupt USP8 regulation. Together, these findings expand the spectrum of germline USP8-associated disease and support dysregulated USP8 activity as a mechanism underlying neurodevelopmental disorder.

## 2. Materials and Methods

### 2.1 Participants

Informed written consent was obtained from all study participants or their legal guardians. Individual 1 was enrolled in the Rare Diseases Now study, approved by the Royal Children’s Hospital Human Research Ethics Committee (HREC/67401/RCHM-2020). Individual 2 was enrolled in the Undiagnosed Diseases Network-Australia, approved by the Royal Children’s Hospital Human Research Ethics Committee (HREC/79712/RCHM-2021). Additional written consent was obtained for publication of clinical photographs; in accordance with medRxiv policy, the photographs are not included in this preprint.

### 2.2 Sequencing and variant analysis

Exome Sequencing (Family 1) and Genome Sequencing (Family 2) data processing was performed using the Centre for Population Genomics CaRDinal platform following the DRAGEN GATK best practices. Reads were aligned to the hg38 reference genome using Dragmap (v1.3.0). Cohort-wide joint calling of single nucleotide variants (SNVs) and small insertion/deletion (indel) variants was performed using GATK HaplotypeCaller (v4.2.6.1) with “--dragen-mode” enabled. Variants were annotated using VEP 110. Structural variant (SV) calling was performed using GATK-SV (Collins et al. 2020). The resulting callset was loaded into CPG’s CaRDinal deployment of *seqr* for analysis (Pais et al. 2022). Mitochondrial variants were called from GS data using the GATK mitochondrial variant calling workflow with MuTect2 in mitochondria mode (Laricchia et al. 2022), and outputs were processed to generate MitoReports for downstream review (https://github.com/bioinfomethods/mitoreport). Sample sex and relatedness quality checks were performed using Somalier (v0.2.15) (Pedersen et al. 2020).

PacBio HiFi sequencing (Family 1) was performed using SMRTbell prep kit 3.0 and barcoded with SMRTbell adapter index plate 96A (Eid et al. 2009). High-molecular weight DNA was extracted from a whole-blood sample using the Nanobind CBB kit and sheared with Megaruptor 3 (PacBio, Menlo Park, CA, USA). Whole-genome sequencing was done using Revio (PacBio, Menlo Park, CA, USA).

Genome alignment was done with minimap2 (version 2.28-r1209) to the hg38 reference. Variants were detected using Clair3 (version 1.0.9) (Zheng et al. 2022) or DeepVariant and DeepTrio (Yun et al. 2021) (version 1.8.0), and phased using WhatsHap (version 2.3) (Martin et al. 2023). Structural variants were called using Sniffles (version 2.6.0) (Smolka et al. 2024). Variants were annotated using ENSEMBL VEP (version 112) (McLaren et al. 2016) and loaded into CPG’s CaRDinal deployment of *seqr* for analysis.

### 2.3 In silico structural modelling

In silico structural modelling was performed to assess the potential effects of p.(Tyr668Ser), p.(Lys657Glu) and the somatic variant p.(Gly664Arg) on the WW-like domain. A USP8 model was generated using AlphaFold3 (Abramson et al. 2024) and the variant positions were examined in the context of the WW-like domain/catalytic domain interface. Predicted interdomain contacts were identified from the model and compared with the experimentally supported interactions reported by Caba et al. (2024).

Molecular dynamics (MD) simulations of the WW-like domain were performed for wild-type USP8 and the p.(Gly664Arg) and p.(Tyr668Ser) variants using a protocol similar to that described previously (Kakihara et al. 2021). Root mean square deviations (RMSDs) of residues 650 to 681 were calculated over 1,000-ns simulations. RMSD probability density distributions were calculated from pooled data from three independent runs per construct.

### 2.4 cDNA preparation and plasmid construction

Human USP8 cDNA was prepared as described previously (Reincke et al. 2015). For the construction of expression plasmids, this cDNA was subcloned into pFLAG-CMV2 (Sigma-Aldrich) to express N-terminal FLAG-tagged USP8. The construction of the FRET probe FRIP8 was described previously (Kakihara et al. 2021). Site-directed mutagenesis was performed using PCR with a PrimeSTAR Mutagenesis Basal Kit (Takara).

### 2.5 Cell culture and plasmid transfection

HEK293 cells were cultured in Dulbecco’s Modified Eagle Medium (Nacalai Tesque) supplemented with 10% fetal bovine serum (FBS), 100 units/ml of penicillin, and 0.1 mg/ml of streptomycin. They were grown in a humidified incubator with 5% CO_2_ at 37°C. Plasmid transfection was performed using polyethylenimine (Polysciences) following the manufacturer’s instructions. Cells were subjected to analyses 48 hours after transfection.

### 2.6 Cell lysis, immunoprecipitation and immunoblotting

Cells were lysed with ice-cold lysis buffer (50 mM Tris-HCl pH 7.4, 1 mM EDTA, 1 mM EGTA, 150 mM NaCl, 50 mM NaF, 1% Triton X-100, 2.5 μg/mL aprotinin, 4.0 μg/mL leupeptin, and 3.3 μg/mL pepstatin). For the immunoprecipitation of FLAG-tagged USP8 for the deubiquitination assay, 1 mM DTT (Nacalai Tesque) was added. The lysates were then centrifuged at 13,500 rpm for 10 minutes at 4°C. The supernatants were subjected to immunoprecipitation and then immunoblotting.

Immunoprecipitation was performed following the manufacturer’s recommended procedures. Supernatants were incubated with equilibrated anti-FLAG M2 affinity gel (Sigma-Aldrich) at 4°C with rotation for two hours. After immunoprecipitation, beads were washed three times with lysis buffer. To elute FLAG-tagged proteins, the beads were incubated in lysis buffer with 200 ng/μl FLAG peptide (Sigma-Aldrich) at 4 °C for 30 min. The eluates were subsequently boiled (99°C, 5 minutes) in SDS-PAGE sample buffer (62.5 mM Tris-HCl, pH 6.8; 2% SDS; 5% 2-mercaptoethanol; 10% glycerol and 0.1 mg/ml bromophenol blue). Samples were separated using SDS-PAGE.

Immunoblotting was performed according to standard protocols. The primary antibodies used for immunoblotting were as follows: anti-FLAG (clone 1E6, Wako, 1:1000 dilution), anti-α-tubulin (clone 10G10, Wako, 1:2000), anti-14-3-3 (#SC-1657, Santa Cruz, 1:1000), and anti-GFP (M048-3, MBL, 1:2000) antibodies. The secondary antibody used was peroxidase-conjugated anti-mouse IgG antibody (GE Healthcare). The signals were detected using the ECL™ Prime Western Blotting Detection Reagent (GE Healthcare) and the ImageQuant™ LAS 4000 mini (GE Healthcare). Densitometric analyses were performed using the ImageJ software (version 1.53a). Co-immunoprecipitated 14-3-3 band intensities were normalised to those of FLAG-USP8 and then to the wild-type value.

### 2.7 Ub–AMC deubiquitinase activity assay

USP8 deubiquitinase activity was assessed using a ubiquitin-7-amido-4-methylcoumarin (Ub–AMC) substrate assay. FLAG-tagged wild-type and variant USP8 proteins were expressed in HEK293 cells and immunoprecipitated. The amounts of immunoprecipitated USP8 were normalised based on Coomassie brilliant blue staining before the assay. USP8 was mixed with 1 μM Ub-AMC (Boston Biochem or Life Sensors) and 10 mM DTT in Tris-buffered saline (TBS) using black, flat-bottom, medium-binding 96-well plates (Thermo Scientific). Plates were placed in a Varioskan LUX microplate reader (Thermo Scientific) and incubated at 37 °C. Deubiquitinase activity was measured by monitoring fluorescence released upon cleavage of Ub-AMC over time under standardised conditions (Durcan et al. 2014). Fluorescence was monitored for 1,000 s at 10-s intervals using excitation and emission wavelengths of 345 and 445 nm, respectively. Background fluorescence measured in the absence of Ub–AMC was subtracted, and values were normalised to the fluorescence of wild-type USP8 at 1,000 s, which was set to 100%.

### 2.8 FRET-based assessment of intramolecular interaction

The interaction between the USP8 WW-like domain and the catalytic domain was assessed using a FRET-based assay. We used FRIP8, a FRET probe containing the USP8 sequence from the WW-like domain to the C-terminus, with EYFP fused to the N-terminus of the WW-like domain and ECFP inserted into a surface loop of the catalytic domain (Kakihara et al. 2021). FRIP8 constructs were expressed in HEK293 cells, and protein expression was confirmed by immunoblotting of cell lysates with an anti-GFP antibody. Samples were added to black, flat-bottom, medium-binding 96-well plates, and fluorescence emission spectra were recorded at wavelength intervals of 5 or 0.5 nm upon excitation of ECFP at 433 nm using a Varioskan LUX microplate reader. The FRET ratio was calculated as the fluorescence intensity at 527 nm (EYFP emission) divided by that at 475 nm (ECFP emission). Under these conditions, the FRET ratio is approximately 0.5 when the intramolecular interaction is disrupted (Kakihara et al. 2021). A reduced FRET ratio was interpreted as reflecting a weakened intramolecular interaction between the WW-like and catalytic domains.

### 2.9 EGFR ubiquitination assay

The effects of the p.(Lys657Glu), p.(Tyr668Ser) and p.(Ser719Pro) USP8 variants on EGFR ubiquitination were assessed in HeLa cells.

Briefly, cells were seeded at a density of 5 × 10^6^ cells in T75 (75 cm^2^) flasks and transfected with 5 μg of either empty vector (EV), wild-type or variant FLAG-tagged USP8 expression plasmid for 48 hours using the Lipofectamine 3000 transfection kit according to the manufacturer’s protocol (#L3000-015, Thermo Fisher Scientific). To reduce basal EGFR activation, the cells were incubated with serum-free medium for 24 hours before treatment with 10 μM MG132 (#M7449, Merck), a proteasome inhibitor, for 4 hours. The cells were then stimulated with 100 ng/ml EGF (#AF-100-15, Thermo Fisher Scientific) for 5 minutes, washed with ice-cold PBS, and lysed with 350 μl of Co-IP lysis buffer (20 mM Tris-HCl, pH 7.4; 150 mM NaCl; 1% Triton X-100; 1 mM EDTA; 1 mM EGTA) containing 1 × Halt protease and phosphatase inhibitor cocktail and 20 mM N-ethylmaleimide (#E3876, Merck). EGFR was then immunoprecipitated by incubating the lysate with Dynabeads M-280 sheep anti-rabbit IgG (Thermo Fisher Scientific), coated with anti-EGFR antibody (#ab52894, Abcam). Immunoblotting analysis was then performed on the Laemmli buffer eluate using anti-EGFR and anti-ubiquitin (#ab303664, Abcam) antibodies. Cell lysates were also immunoblotted with anti-FLAG antibody (F1804, Sigma-Aldrich) to confirm plasmid expression.

### 2.10 Statistical analysis

Data are presented as the mean ± SD of three independent experiments unless otherwise stated. Statistical significance was determined using an unpaired, two-tailed Student’s t-test, or one-way ANOVA followed by Šídák’s multiple-comparison test when each variant was compared with wild-type USP8.

## 3. Results

### 3.1 Clinical findings

We identified two unrelated individuals with a distinctive neurodevelopmental disorder who are heterozygous for *de novo* missense variants in *USP8*. Individual 1 is a male who was born after a pregnancy complicated by intrauterine growth restriction (IUGR) noted in the third trimester. He was born in good condition by Caesarean section for prolonged spontaneous labour at term with a birth weight of 2010 grams and spent three weeks in a special care nursery for feed establishment but had no other neonatal issues. He presented in early childhood (0–5 years) with developmental delay and episodic regression, feeding difficulties, obstructive sleep apnoea, and growth failure. His early motor and speech milestones were delayed, and he remained largely non-verbal at 6–10 years of age, and was socially appropriate. He is able to follow 1-2 word instructions with repetition and has memory difficulties with retaining learned commands. Clinical assessment identified growth restriction with relative sparing of head circumference (see Table 1), hypertrichosis and distinctive facial features, including a low anterior and posterior hairline, wide arched eyebrows, mild hypertelorism, midface retrusion, a depressed nasal bridge with an upturned nose, and anteverted nares. There was initial suspicion for a creatine transporter defect, storage disorder or Cantu syndrome, but these were not supported by biochemical assays and a skeletal survey, which showed normal results.

**Table 1.** Clinical characteristics of individuals with de novo *USP8* variants.

| **Feature** | **Individual 1 (this study)** | **Individual 2 (this study)** | **Individual 3 (Cohen et al. 2019)** | **Individual 4 (Sakamoto et al. 2024)** |
|---|---|---|---|---|
| **Variant** | NM_005154.5:c.2003A>C,<br>p.(Tyr668Ser) | NM_005154.5:c.1969A>G,<br>p.(Lys657Glu) | NM_005154.5:c.2155T>C, p.(Ser719Pro) # | NM_005154.5:c.687_2234del, p.(Val230_Lys745del) |
| **Domain** | WW-like autoinhibitory | WW-like autoinhibitory | 14-3-3 binding motif | WW-like, 14-3-3 binding motif, Rhodanese |
| **Inheritance** | Germline (de novo) | Germline (de novo) | Germline (de novo) | Germline (de novo) |
| **Sex** | Male | Male | Female | Female |
| **Age at last assessment** | 6–10 years | 0–5 years | 16–20 years | 6–10 years |
| **Age/cause of death** | - | 0–5 years /respiratory arrest | - | - |
| **Growth** | Wt 14.8 kg (-4.59 SD); Ht 108 cm (-3.07 SD); HC 52.2 cm (-0.04 SD) | Ht Z-score -2.95 | Wt -1.1 SD; Ht -2.8 SD at 11–15 years<br>Wt -0.42 SD, Ht -4.8 SD at 11–15 years | Wt 10.8 kg (-3.1 SD); Ht 85 cm (-7.7 SD) at 6–10 years |
| **Poor feeding** | + | + | - | + |
| **Microcephaly** | No | Z-score -3.22 | - | - |
| **Short stature** | + | + | + | + |
| **Developmental delay** | + moderate | + severe | + | + severe |
| **Regression** | + (onset 0–5 years) | + (onset 0–5 years) | - | No developmental milestones achieved |
| **Hearing loss** | Mixed hearing loss - 6-7 sets of grommets | + | - | Suspected |
| **Eye** | High myopia | Bilateral generalised retinal degeneration | Mild esotropia | Cataracts |
| **Hypotonia** | + | - | - | + |
| **Seizures** | - | - | - | + |
| **Hypertrichosis** | + | + | + | - |
| **Skeletal** | - | Pectus excavatum, small and large joint contractures | High arched palate, genu valgum, pes planus, scoliosis | Scoliosis, hip dislocation, thoracic deformity |
| **Cushing Disease** | - | - | + (at 11–15 years) | - (tested at 6–10 years) |
| **Biochemical evaluation for hypercortisolism** | Normal random cortisol<sup>a</sup> | N/A | Elevated midnight serum cortisol and urinary free cortisol, non-suppressed ACTH, abnormal dexamethasone and CRH testing<sup>a</sup> | Plasma ACTH not elevated<sup>a</sup> |
| **Other endocrine features** | - | - | Partial GH deficiency; hyperinsulinism; hyperglycaemia | Hyperinsulinaemic hypoglycaemia |
| **MRI** | Normal | At 0–5 years: Optic nerve sheath swelling, bilateral papilloedema, widened extra-axial spaces, increased prepontine cistern. | Delayed myelination without anatomic effects<br>At 16–20 years: 9mm hypoenhancing pituitary adenoma, ventriculomegaly | Progressive cerebellar atrophy, progressive cerebral atrophy, thin corpus callosum, brainstem hypoplasia, ventriculomegaly |
| **Dysmorphic features** | Midface retrusion, low posterior hairline, anteverted nares | Thick arched eyebrows, hypertelorism, downslanting palpebral fissures, narrowed nasal cavities, thick and fleshy ears, gum hypertrophy | Downslanting palpebral fissures, low-set and long ears, small mouth and chin, dysplastic nails with onychomycosis | Frontal bossing, arched eyebrows, hypertelorism, epicanthus, bilateral cataract, depressed nasal root, anteverted nares, long philtrum, low-set ears, micrognathia, short neck, arthrogryposis at extremities, rocker bottom feet |
| **Other features** |  | Recurrent viral infections, bronchial wall thickening and narrowed right upper bronchus and lower branches, cholelithiasis | Ichthyosiform hyperkeratosis, chronic lung disease, chronic kidney disease, dilated cardiomyopathy with congestive heart failure, restrictive lung disease | Cardiomyopathy, chronic lung disease, tracheomalacia, oedematous skin |

#p.(Ser719Pro) accounts for approximately 4% of Cushing disease-associated variants in the USP8 14-3-3 binding motif and is distinct from p.(Ser718Pro), which is found in approximately 25% of cases. +, present; -, not present; N/A, not available or observed. Individuals 3 and 4 are previously published germline cases included for phenotypic comparison; <sup>a</sup>Ind 1: random cortisol 264 nmol/L (100–440). Ind 3: UFC 94 µg/24 h, midnight serum cortisol 19.7 µg/dL, ACTH 33.6 pg/mL (11–15 y); midnight cortisol 23.6 µg/dL, ACTH 57.6 pg/mL (16–20 y), CRH stimulation test increased ACTH 64%, high-dose dexamethasone suppression from 20.3 µg/dL to 1.8 µg/dL ( 91% decrease). Ind 4: ACTH 2.9 pg/mL (6–10 y), 7.6 pg/mL (6–10 y; ref 14.9 ± 7.2). Wt, weight; Ht, height; HC, head circumference; GH, growth hormone; ACTH, adrenocorticotropic hormone; UFC, urinary free cortisol; CRH, corticotropin-releasing hormone.

Individual 2 was male and initially presented antenatally in the second trimester with ultrasound findings of a Blake’s pouch cyst, two-vessel cord and growth restriction. In the third trimester, growth restriction persisted (estimated fetal weight <1st centile) and short long bones were identified. Oligohydramnios was identified later in pregnancy. Post-birth, he required low-flow oxygen for 2 months for pulmonary hypoplasia and nasogastric tubes for feeding during infancy. Trio exome sequencing performed in infancy for investigation of growth restriction, global developmental delay, mixed hearing impairment, and mild dysmorphism was uninformative. Later in early childhood (0–5 years), he re-presented with pre-operative hypercapnic respiratory failure and was noted to have severe-profound global developmental delay, feeding difficulties, obstructive sleep apnoea, and bilateral mixed hearing impairment. Clinical assessment identified short stature (Z-score −2.95), microcephaly (Z-score −3.22), an open anterior fontanelle, pectus excavatum, and small and large joint contractures. Head examination revealed narrowed external auditory meatuses, hypertrichosis and distinctive facial features, including thick, arched eyebrows, hypertelorism, downslanting palpebral fissures, narrowed nasal cavities, gum hypertrophy, and thick, fleshy ears. There was initial suspicion for a storage disorder, but this was not supported by normal biochemical assays. Ultra-rapid trio genome sequencing was uninformative. He had an out-of-hospital respiratory arrest and died at 0–5 years of age.

Both individuals showed overlapping features, including developmental delay, growth failure, hypertrichosis and recognisable facial gestalt (Table 1, Figure 1).

**Fig. 1.**
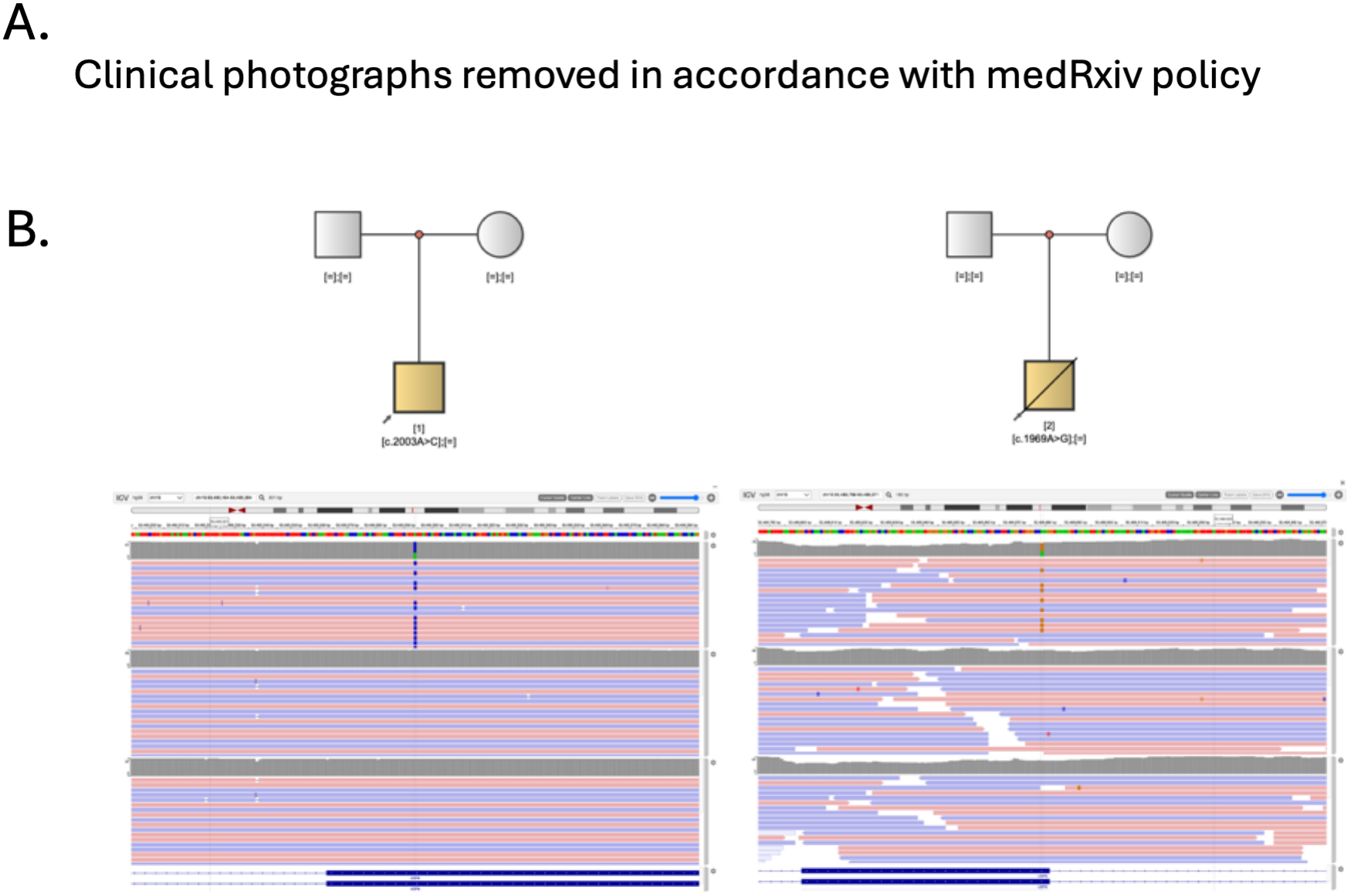
Clinical and genetic overview of individuals with de novo USP8 variants. A. Clinical photographs of Individuals 1 and 2 have been removed in accordance with medRxiv policy. Shared facial features are listed in Table 1 and described in Section 3.1 B. Pedigrees and IGV alignments showing de novo *USP8* variants in two unrelated families. Long-read genome alignment is shown for individual 1 and short-read genome alignment for individual 2

### 3.2 Trio sequencing identified de novo USP8 WW-like domain variants

Trio-based sequencing identified *de novo* monoallelic missense variants in *USP8* in both individuals. Individual 1 had NM_005154.5:c.2003A>C resulting in p.(Tyr668Ser). Individual 2 had NM_005154.5:c.1969A>G resulting in p.(Lys657Glu). The *de novo* status of both variants was supported by trio sequencing, comprising exome sequencing and PacBio long-read genome sequencing for Individual 1, and short-read genome sequencing for Individual 2 (Figure 1). Maternity and paternity were confirmed using Somalier (Pedersen et al. 2020).

Both variants were rare in gnomAD and were absent in the unaffected parents. The affected residues are highly conserved across vertebrate orthologues and localise to the USP8 WW-like domain. In silico prediction supported a deleterious effect on protein function, with AlphaMissense scores of 0.9966 for p.(Tyr668Ser) and 0.9871 for p.(Lys657Glu). Interestingly, p.(Tyr668Ser) is present in 1 heterozygous individual and p.(Lys657Glu) in 2 heterozygous individuals in gnomAD v4.1. However, the reported allele balances were <30%, raising the possibility that these observations may represent mosaicism.

The independent occurrence of two *de novo* variants in the same USP8 regulatory domain in individuals with overlapping neurodevelopmental phenotypes supports the pathogenic relevance of WW-like domain dysregulation.

### 3.3 Disease-associated USP8 variants cluster in the WW-like domain and the 14-3-3-binding motif

Disease-associated USP8 variants identified in this study and reported previously are summarised in Figure 2A and Table 2. Within the WW-like domain, p.(Lys657Glu) and p.(Tyr668Ser) are the germline *de novo* variants reported here (Table 1), whereas p.(Gly664Arg) was identified as a somatic variant in a Cushing disease tumour and shown to partially reduce 14-3-3 binding (Treppiedi et al. 2021). Within the 14-3-3BM, p.(Ser719Pro) was reported as a germline variant in a patient with developmental delay who also developed Cushing disease (Cohen et al. 2019). p.(Ser718del), p.(Ser718Pro), p.(Pro720Arg) and p.(Pro720Gln) are among the most frequently identified somatic variants in Cushing disease tumours, whereas p.(Ser719Pro) has been reported less often (Reincke et al. 2015; Ma et al. 2015; Perez-Rivas et al. 2015; Hayashi et al. 2016). In addition, p.(Val230_Lys745del), a large deletion encompassing both the WW-like domain and the 14-3-3BM, was reported as a germline variant in a patient with developmental delay (Sakamoto et al. 2024). Disease-associated USP8 variants therefore cluster in the WW-like domain and the 14-3-3BM.

**Fig. 2.**
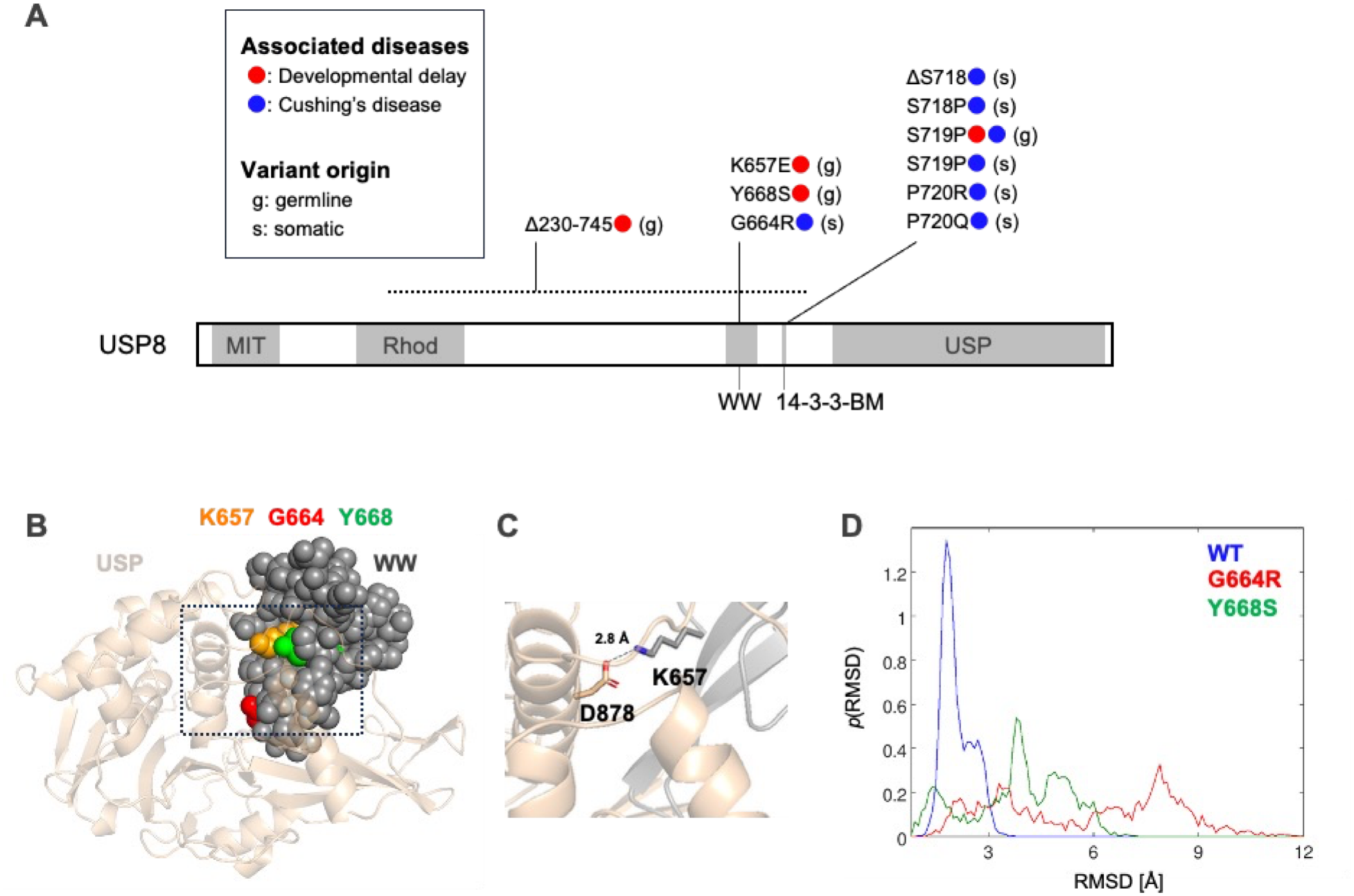
Structural modelling of USP8 WW-like domain variants. (A) Disease-associated variants in the WW-like domain and the 14-3-3-binding motif (14-3-3BM), by disease and origin (g, germline; s, somatic). (B) AlphaFold3 model of the WW-like/catalytic domain complex, with Lys657, Gly664 and Tyr668 at the interface. (C) Close-up of the boxed region in B, showing the predicted salt bridge between Lys657 and Asp878 (2.8 Å). (D) RMSD density of WW-like domain residues 650 to 681 from MD simulations (1,000 ns; three runs pooled per construct)

**Table 2.**
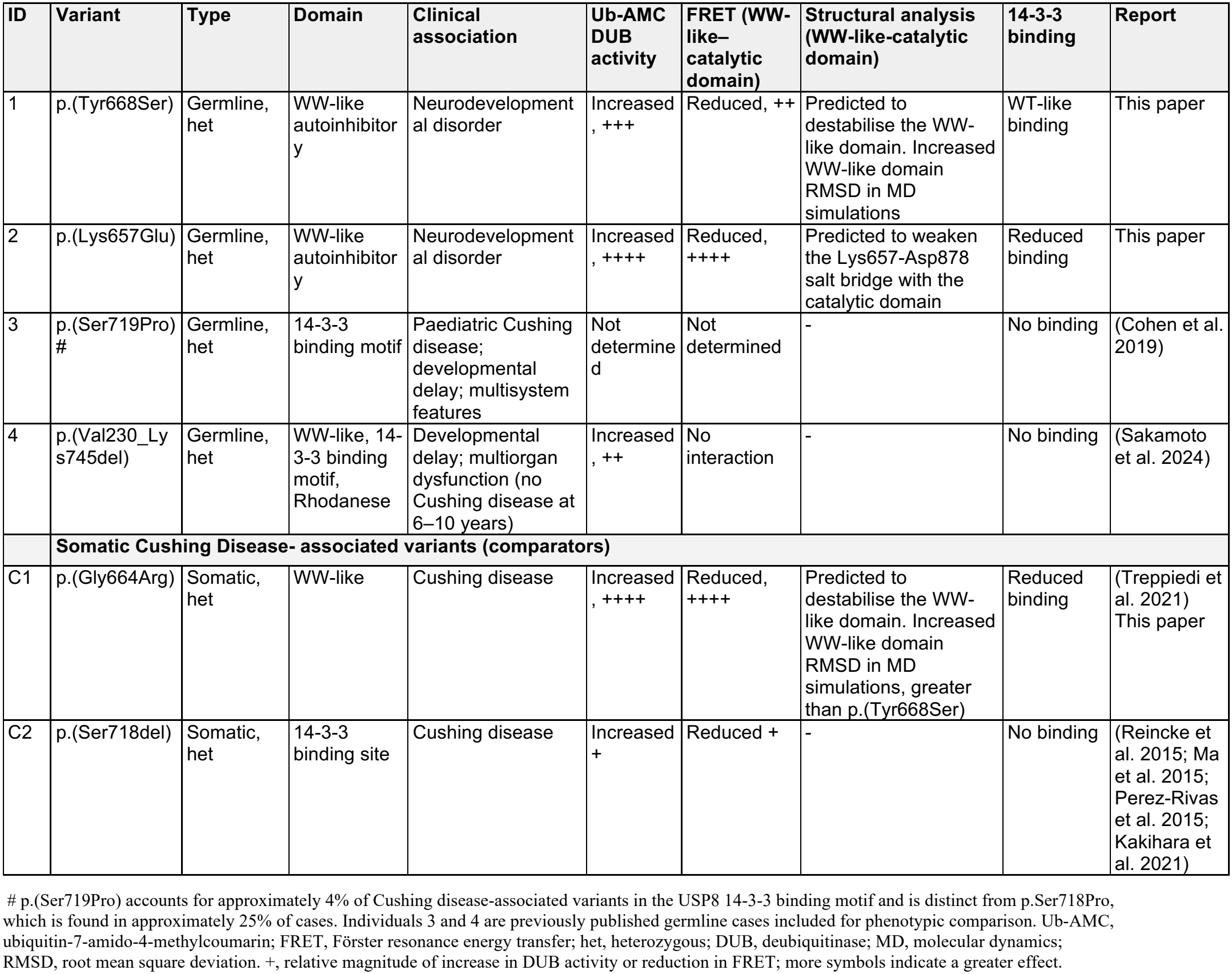
Variants and functional evidence.

| **ID** | **Variant** | **Type** | **Domain** | **Clinical association** | **Ub-AMC DUB activity** | **FRET (WW-like–catalytic domain)** | **Structural analysis (WW-like-catalytic domain)** | **14-3-3 binding** | **Report** |
|---|---|---|---|---|---|---|---|---|---|
| 1 | p.(Tyr668Ser) | Germline, het | WW-like autoinhibitory | Neurodevelopmental disorder | Increased, +++ | Reduced, ++ | Predicted to destabilise the WW-like domain. Increased WW-like domain RMSD in MD simulations | WT-like binding | This paper |
| 2 | p.(Lys657Glu) | Germline, het | WW-like autoinhibitory | Neurodevelopmental disorder | Increased, ++++ | Reduced, ++++ | Predicted to weaken the Lys657-Asp878 salt bridge with the catalytic domain | Reduced binding | This paper |
| 3 | p.(Ser719Pro) # | Germline, het | 14-3-3 binding motif | Paediatric Cushing disease; developmental delay; multisystem features | Not determined | Not determined | - | No binding | (Cohen et al. 2019) |
| 4 | p.(Val230_Lys745del) | Germline, het | WW-like, 14-3-3 binding motif, Rhodanese | Developmental delay; multiorgan dysfunction (no Cushing disease at 6–10 years) | Increased, ++ | No interaction | - | No binding | (Sakamoto et al. 2024) |
|  | **Somatic Cushing Disease- associated variants (comparators)** |  |  |  |  |  |  |  |  |
| C1 | p.(Gly664Arg) | Somatic, het | WW-like | Cushing disease | Increased, ++++ | Reduced, ++++ | Predicted to destabilise the WW-like domain. Increased WW-like domain RMSD in MD simulations, greater than p.(Tyr668Ser) | Reduced binding | (Treppiedi et al. 2021)<br>This paper |
| C2 | p.(Ser718del) | Somatic, het | 14-3-3 binding site | Cushing disease | Increased + | Reduced + | - | No binding | (Reincke et al. 2015; Ma et al. 2015; Perez-Rivas et al. 2015; Kakihara et al. 2021) |

\# p.(Ser719Pro) accounts for approximately 4% of Cushing disease-associated variants in the USP8 14-3-3 binding motif and is distinct from p.Ser718Pro, which is found in approximately 25% of cases. Individuals 3 and 4 are previously published germline cases included for phenotypic comparison. Ub-AMC, ubiquitin-7-amido-4-methylcoumarin; FRET, Förster resonance energy transfer; het, heterozygous; DUB, deubiquitinase; MD, molecular dynamics; RMSD, root mean square deviation. +, relative magnitude of increase in DUB activity or reduction in FRET; more symbols indicate a greater effect.

The WW-like domain autoinhibits USP8 by binding to its catalytic USP domain (Kakihara et al. 2021). AlphaFold modelling predicted that the WW-like domain interacts with the ubiquitin-binding pocket of the catalytic domain, with Lys657, Gly664 and Tyr668 located at the interface (Figure 2B). Structural modelling supported a distinct effect for each variant. Lys657 is predicted to form a salt bridge with Asp878 in the catalytic domain (AlphaFold; Caba et al. 2024; Figure 2C), and p.(Lys657Glu) is therefore predicted to weaken this interdomain contact, consistent with the enhanced deubiquitinase activity previously reported for this substitution. Tyr668 does not form interdomain salt bridges or hydrogen bonds in the predicted structure; instead, Tyr668 contacts Pro680 within the WW-like domain, so p.(Tyr668Ser) is predicted to affect the stability of the WW-like domain rather than the interdomain interface. The somatic comparator p.(Gly664Arg) was likewise predicted to destabilise the WW-like domain (Figure 2D). In MD simulations, both p.(Gly664Arg) and p.(Tyr668Ser) increased the RMSD of the WW-like domain, with a greater increase for p.(Gly664Arg), indicating greater structural deviation from the reference conformation (Figure 2D).

### 3.4 USP8 deubiquitinating enzyme activity and binding assays

To determine whether the p.(Tyr668Ser) and p.(Lys657Glu) variants affect USP8 function, we assessed them in three complementary assays: a deubiquitinating activity (Ub-AMC), intramolecular interaction between the WW-like and catalytic domains (FRET), and 14-3-3 binding. In each assay, the patient variants were compared with activating variants associated with Cushing disease, including p.(Gly664Arg) and p.(Ser718del). We also included three general population WW-like domain variants from gnomAD v4.1, p.(Val648Ile) [42 heterozygous], p.(Pro672Ser) [26 heterozygous], and p.(Met678Thr) [18 heterozygous] as negative controls in the FRET and 14-3-3 binding assays.

In the Ub-AMC assay, wild-type USP8 showed low deubiquitinating activity, consistent with autoinhibition, whereas both patient variants were markedly more active, with the increase greater for p.(Lys657Glu) than for p.(Tyr668Ser). The p.(Gly664Arg) somatic comparator was similarly elevated, and p.(Val230_Lys745del) also increased activity, whereas the increase for p.(Ser718del) was numerically smaller (Figure 3A-C). These findings indicate that both patient variants enhance USP8 catalytic activity, consistent with a model in which disruption of the WW-like domain weakens autoinhibition and increases access to the catalytic site.

**Fig. 3.**
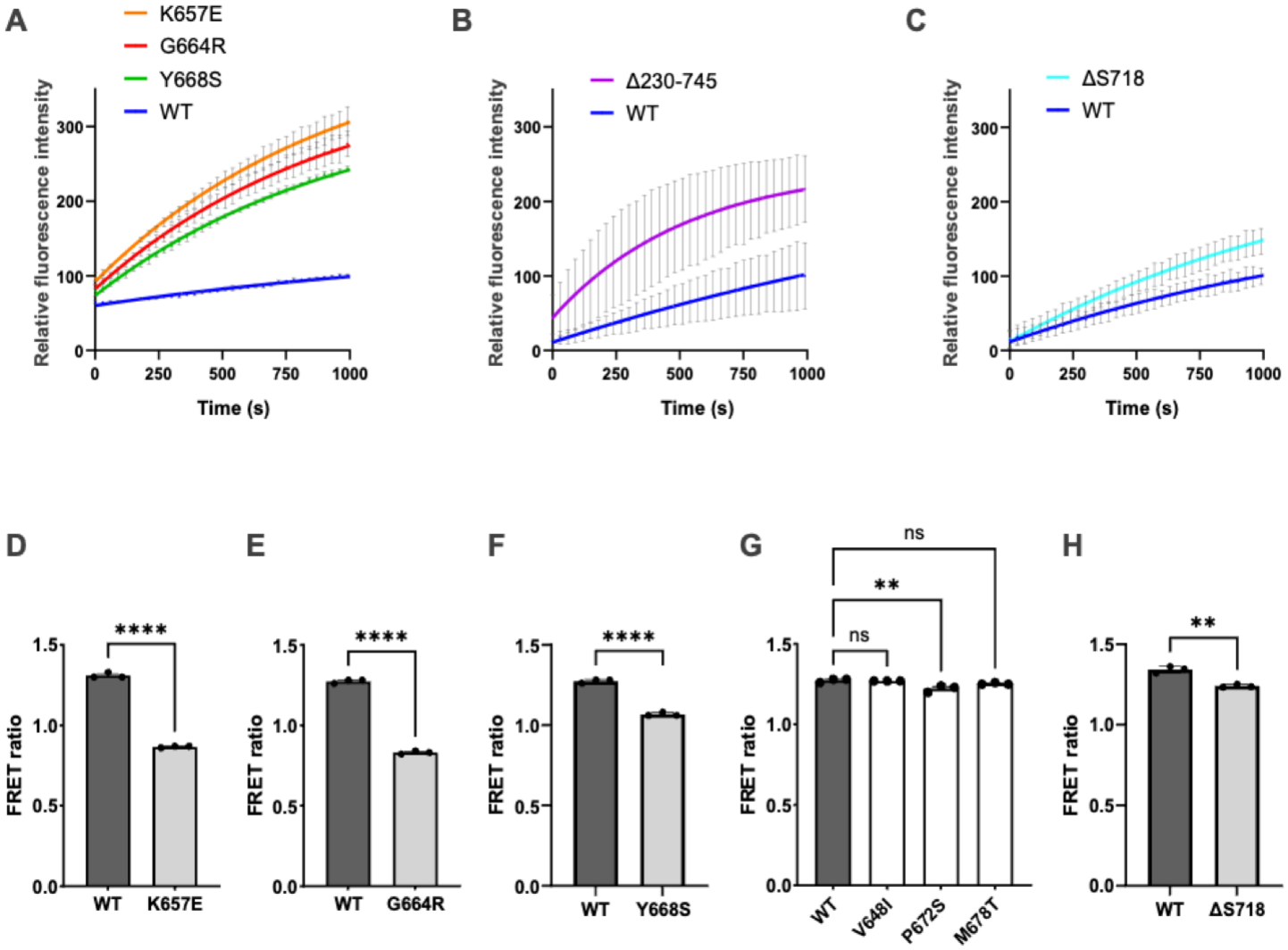
Effect of USP8 variants on WW-like/catalytic domain interaction and deubiquitinase activity. (A to C) Ub–AMC activity of immunoprecipitated FLAG-USP8, normalised to wild type at 1,000 s. Mean ± SD; A shows triplicate measurements, and B and C use n = 3. (D to H) FRET ratios of FRIP8 variants in HEK293 cell lysates: patient variants and p.(Gly664Arg) in D to F, general population gnomAD variants in G, p.(Ser718del) in H. Mean ± SD, n = 3; unpaired two-tailed t-test, except G (one-way ANOVA with Šídák’s test against wild type). ****P < 0.0001; ***P < 0.001; **P < 0.01; *P < 0.05; ns, not significant

Because the WW-like domain regulates USP8 through intramolecular interaction with the catalytic domain, we next examined this interaction by FRET. Wild-type USP8 produced a FRET ratio of approximately 1.3, well above the value of about 0.5 expected without the intramolecular interaction, consistent with proximity between the WW-like and catalytic domains. Both patient variants reduced the FRET ratio to 0.8 to 0.9 for p.(Lys657Glu) and 1.1 for p.(Tyr668Ser), indicating weakened intramolecular interactions. The p.(Gly664Arg) somatic comparator similarly reduced the FRET ratio to 0.8 to 0.9 (Figure 3D-F). In contrast, the general population variants largely resembled the wild type: p.(Val648Ile) and p.(Met678Thr) did not change the FRET ratio, and p.(Pro672Ser) caused only a slight reduction (Figure 3G). The p.(Ser718del) variant produced only a modest reduction (Figure 3H), consistent with its established action through the 14-3-3BM rather than the WW-like/catalytic domain interaction. This reduced interdomain interaction provides a mechanistic explanation for the increased catalytic activity, and together the two assays support a model in which p.(Tyr668Ser) and p.(Lys657Glu) impair WW-like domain-mediated autoinhibition.

We also examined 14-3-3 binding. Neither p.(Tyr668Ser) nor p.(Lys657Glu) abolished 14-3-3 binding: p.(Tyr668Ser) bound 14-3-3 at wild-type levels, whereas p.(Lys657Glu) and the p.(Gly664Arg) somatic comparator reduced binding to approximately two-thirds and one-third of wild type, respectively (Figure 4A, B). The three general population variants did not reduce binding (Figure 4A). In contrast, all variants tested within the 14-3-3BM and p.(Val230_Lys745del) abolished 14-3-3 binding (Figure 4C). The WW-like domain variants therefore reduce but do not abolish 14-3-3 binding.

**Fig. 4.**
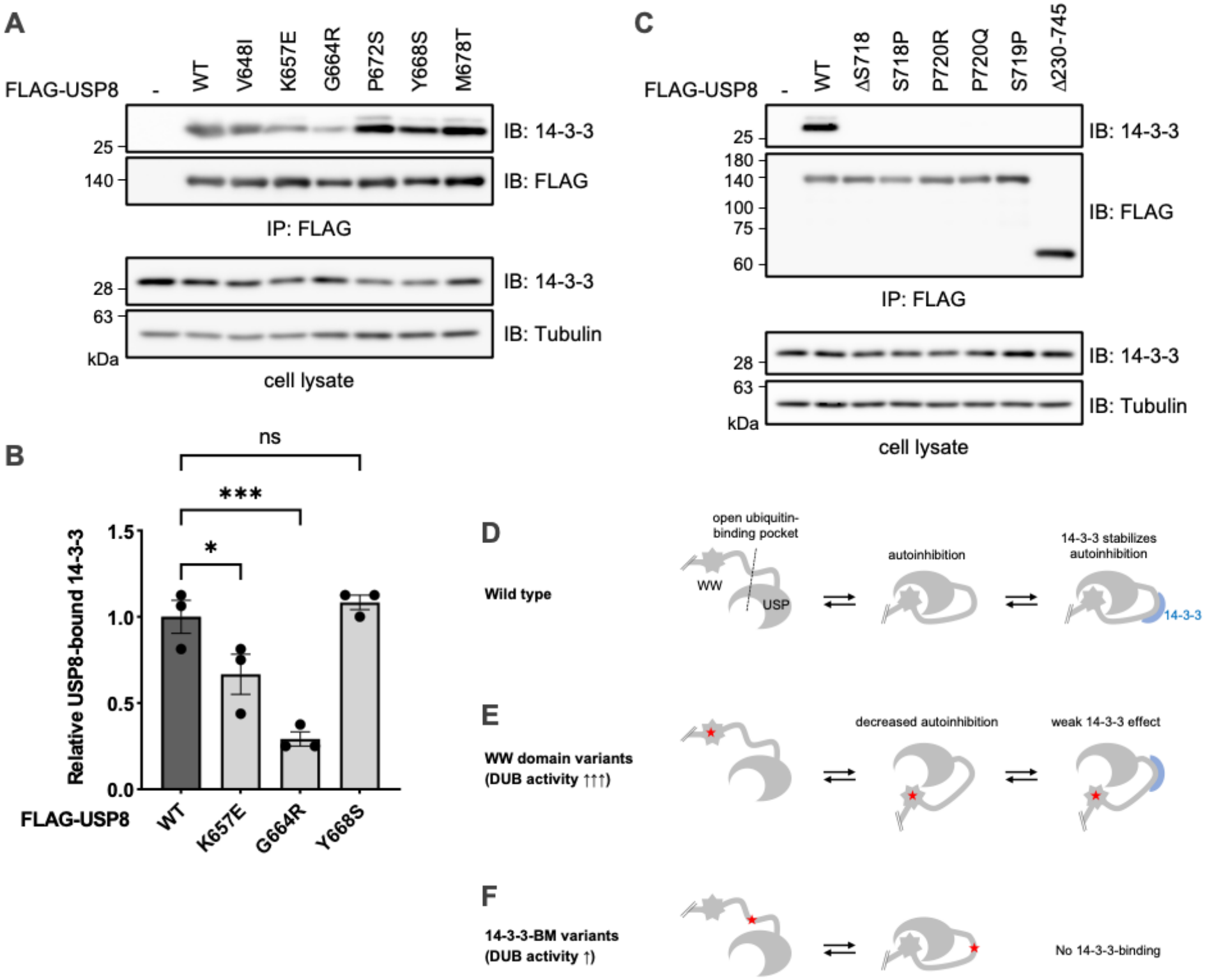
Functional consequences of USP8 WW-like domain variants. (A) Co-immunoprecipitation of 14-3-3 with FLAG-USP8 carrying WW-like domain or general population variants. (B) Quantification of A: 14-3-3 normalised to FLAG-USP8, with wild type set to 1. Mean ± SD, n = 3; one-way ANOVA with Šídák’s test against wild type. ***P < 0.001; *P < 0.05; ns, not significant. (C) As in A, for 14-3-3BM variants and p.(Val230_Lys745del). (D to F) Proposed model of USP8 activation. (D) In wild type, the WW-like domain autoinhibits USP activity and 14-3-3 stabilises this state. (E) WW-like domain variants impair autoinhibition, so activity rises sharply. (F) 14-3-3BM variants lose 14-3-3 binding, so activity rises moderately

### 3.5 USP8 variants reduce EGFR ubiquitination

To test whether the increased catalytic activity measured against a model substrate extends to a physiological substrate in intact cells, we measured EGFR ubiquitination in HeLa cells expressing FLAG-tagged wild-type USP8 or the WW-like domain variants p.(Tyr668Ser) and p.(Lys657Glu), including the previously published pathogenic germline 14-3-3BM variant p.(Ser719Pro) for comparison.

After EGF stimulation, EGFR ubiquitination was reduced in cells expressing USP8 p.(Lys657Glu), p.(Tyr668Ser) or p.(Ser719Pro) compared with wild-type USP8 (Fig. S1), to approximately half of the wild-type level in each case (Fig. S2; mean ± SD, n = 3; P < 0.05 for each comparison). Immunoprecipitated EGFR was comparable across lanes, and anti-FLAG immunoblotting of the lysates confirmed expression of each construct. Reduced ubiquitination of the substrate in the presence of each variant is consistent with increased USP8 deubiquitinase activity, and extends the Ub-AMC findings to an endogenous substrate in cells.

Taken together, the two *de novo* variants cluster within the USP8 WW-like regulatory domain and converge on shared functional consequences: increased deubiquitinase activity, reduced WW-like/catalytic domain interaction, and reduced ubiquitination of EGFR in cells, while 14-3-3 binding was reduced for p.(Lys657Glu) and preserved for p.(Tyr668Ser). These findings support a disease mechanism involving dysregulated USP8 activity caused by impaired WW-like domain-mediated autoinhibition.

## 4. Discussion

In this study, we describe two unrelated individuals with a neurodevelopmental disorder and *de novo* heterozygous missense variants in the WW-like domain of *USP8*. The variants, p.(Tyr668Ser) and p.(Lys657Glu), affect conserved residues within the WW-like domain, which is involved in intramolecular regulation of USP8 catalytic activity (Kakihara et al. 2021). Functional analysis demonstrated that they both increased deubiquitinating enzyme activity by reducing the interaction between the WW-like and catalytic domains. Both variants also reduced the ubiquitination of endogenous EGFR, indicating that the increase in activity measured against a model substrate extends to a physiological USP8 substrate.

Together, these genetic and functional data support a role for dysregulated USP8 activity in neurodevelopmental disorders. More broadly, every disease-associated variant tested in the deubiquitinase assay, germline or somatic, showed increased USP8 deubiquitinase activity, suggesting that hyperactivation through impaired autoinhibition is a common molecular consequence.

The identification of two independent *de novo* variants affecting the same regulatory domain in individuals with overlapping neurodevelopmental phenotypes, together with their rarity in population databases, evolutionary conservation, structural plausibility, and functional effects, all support pathogenicity. Functional assays showed that the variants in both individuals had clear gain-of-function effects, whereas the general population variants tested showed little or no functional effect. These findings support a gain-of-function disease mechanism involving dysregulated USP8 enzymatic activity rather than loss of USP8 function. Our findings also suggest that WW-like domain and 14-3-3BM variants activate USP8 through distinct mechanisms. WW-like domain variants reduced the FRET ratio but did not abolish 14-3-3 binding; the partial reductions in 14-3-3 binding seen with p.(Lys657Glu) and p.(Gly664Arg) may reflect conformational changes. These variants may impair autoinhibition, thereby increasing access to the ubiquitin-binding pocket and enhancing deubiquitinase activity (Figure 4D, E). In contrast, 14-3-3BM variants almost completely abolished 14-3-3 binding while p.(Ser718del) produced only modest changes in FRET ratio and deubiquitinase activity. Because 14-3-3 stabilises the closed, autoinhibited conformation of USP8 (Caba et al. 2024), loss of 14-3-3 binding may shift the conformational equilibrium towards the open state without necessarily disrupting the intrinsic interaction between the WW-like and catalytic domains (Figure 4F). Consistent with this, p.(Val230_Lys745del), which removes both the WW-like domain and the 14-3-3BM, abolished both the interdomain interaction and 14-3-3 binding and increased deubiquitinase activity.

A previously reported germline variant in the 14-3-3BM, p.(Ser719Pro), was identified in an individual who developed Cushing disease at 11–15 years of age together with developmental delay and multisystem features (Cohen et al. 2019). In the EGFR ubiquitination assay, p.(Ser719Pro) reduced substrate ubiquitination to a similar degree as the two WW-like domain variants, consistent with a gain-of-function effect for this germline variant. A germline p.(Val230_Lys745del) deletion was also associated with severe developmental delay and multiorgan abnormalities, without Cushing disease by 6–10 years of age (Sakamoto et al. 2024). Thus, the phenotypes of these individuals overlap with those described with respect to developmental and multisystem involvement, although the clinical presentations are not identical (Table 1). At a broader level, germline variants can produce constitutional USP8 hyperactivation across multiple tissues, whereas somatic variants in Cushing disease result in corticotroph-restricted hyperactivation, which may help explain the broader developmental and multisystem manifestations of germline disease.

In the two individuals reported here, neurodevelopmental features were particularly prominent, whereas endocrine manifestations were prominent in the individual with the p.(Ser719Pro) variant, with multisystem involvement observed across all reported germline cases. These observations raise the possibility that the affected regulatory region may influence the phenotypic spectrum of germline USP8 variants; however, the small number of reported cases precludes a firm genotype-phenotype correlation. Neither individual in the present study showed Cushing disease; however, because Cushing disease developed at 11–15 years of age in the p.(Ser719Pro) case and Individual 2 died at 0–5 years of age, the endocrine natural history of germline WW-like domain variants remains uncertain. Longitudinal follow-up of Individual 1 will therefore be important to assess potential endocrine manifestations later in life.

The mechanism suggested by our data points to missense variants that perturb the WW-like regulatory domain and alter its interaction with the catalytic domain. Additional cases will be needed to determine whether different classes of germline *USP8* variation produce distinct phenotypes.

Increased deubiquitination of EGFR is one consequence of these *USP8* variants in cells, but the remaining downstream substrates and pathways responsible for the human phenotype remain to be fully defined. Further studies using neuronal models, or patient-derived cells, and analyses of USP8-dependent trafficking and ubiquitin signalling will be important to clarify how increased USP8 activity leads to neurodevelopmental and multisystem manifestations.

In conclusion, we report two unrelated individuals with neurodevelopmental disorders carrying *de novo USP8* missense variants in the WW-like domain. Functional data support disruption of intramolecular USP8 regulation, accompanied by increased deubiquitinase activity and weakened interaction between WW-like/catalytic domains, and reduced ubiquitination of EGFR. These findings expand the spectrum of germline USP8-associated disease and support gain-of-function dysregulation of USP8 as a mechanism underlying neurodevelopmental disorders.

## Statements and Declarations

The Rare Disease Flagship acknowledges financial support from The Royal Children’s Hospital Foundation, the Murdoch Children’s Research Institute, The Fox Family Foundation, the Andrew and Geraldine Buxton Foundation, and The Pierce Armstrong Foundation.

The Australian Undiagnosed Diseases Network (UDN-Aus) acknowledges financial support from the Australian Government’s Medical Research Future Fund (MRFF) (2007567), Australian Genomics, and the Centre for Population Genomics (Garvan Institute of Medical Research and Murdoch Children’s Research Institute). The research conducted at the Murdoch Children’s Research Institute (MCRI) was supported by the Victorian Government’s Operational Infrastructure Support Program. J.C. is generously supported by The Royal Children’s Hospital Foundation as the Chair in Genomic Medicine. A.A.S. is generously supported by the Hillcrest Foundation (Perpetual Trustees).

The analysis was supported by the Centre for Population Genomics (Garvan Institute of Medical Research and Murdoch Children’s Research Institute) and funded in part by a National Health and Medical Research Council (NHMRC) Investigator Grant (2009982), the MRFF Genomics Health Futures Mission (2008820 and 2032931), and Australian BioCommons’ GUARDIANS program, which is enabled by National Collaborative Research Infrastructure Strategy (NCRIS) investment via Bioplatforms Australia.

In some cases, clinical genomic sequencing data were generated by a laboratory accredited by the National Association of Testing Authorities, Australia (NATA) and transferred to the UDN-Aus study for research analysis. This was made possible by Victorian Clinical Genetics Services.

The contents of this published material are solely the responsibility of the authors and do not reflect the views of the Commonwealth of Australia or the NHMRC.

This work was supported by JSPS KAKENHI (grant numbers JP21H02474, JP22KJ1308, JP25K02700, and JP26K09882), the Japan Agency for Medical Research and Development (AMED) (grant numbers JP23ym0126806j0002 and JP26ym0126806j0005), the Research Support Project for Life Science and Drug Discovery (Basis for Supporting Innovative Drug Discovery and Life Science Research (BINDS)) from AMED (grant number JP26ama121023), and the Takeda Science Foundation.

## Author Contributions

Data Curation: RR, MYN, CG, KK, YT, RA, KM

Formal Analysis: RR, CG, TF

Funding Acquisition: KM, MK, JC, CS, KK, TF

Methodology: KK,KM, MW, EF, AAS

Supervision: TYT, CS, KM, TF

Writing – Original Draft Preparation: RR, TF

Writing – Review & Editing: All authors

## Data Availability Statement

The data supporting the findings presented in Figures 2–4 and the associated analyses are available from the corresponding authors upon reasonable request. The underlying experimental data are retained in the laboratory of Toshiaki Fukushima at the Institute of Science Tokyo, and data for the EGFR ubiquitination assay are retained in the Cancer Genetics Laboratory, Kolling Institute of Medical Research, University of Sydney

