## Supplementary Figures for "De novo variants in the USP8 WW-like autoinhibitory domain cause a neurodevelopmental disorder through increased deubiquitinase activity"

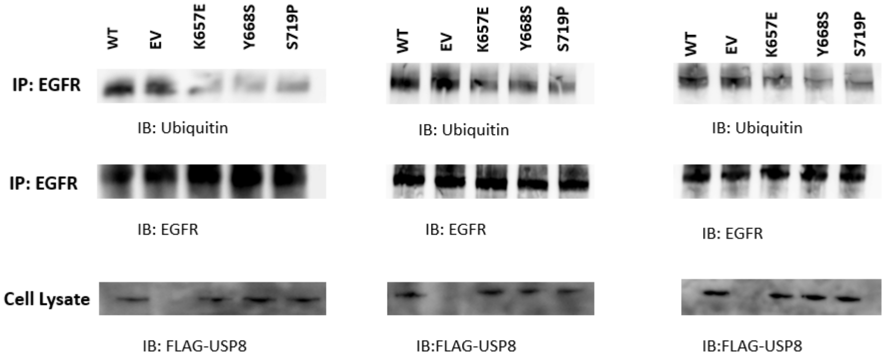



*Fig. S1 HeLa cells were transfected with empty vector (EV), FLAG-tagged USP8 wild-type (WT), K657E, Y668S or S719P expression vectors and stimulated with EGF for 5 min. EGFR was immunoprecipitated (IP) from the cells and immunoblotted (IB) with anti-Ubiquitin (top) or anti-EGFR (bottom) antibody. Cell lysates were also immunoblotted with anti-FLAG*

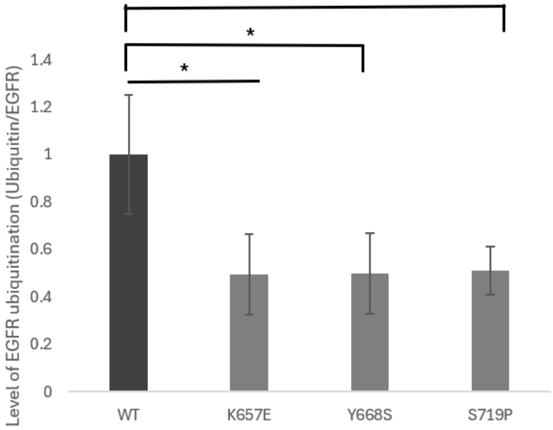



*Fig. S2 Quantification of the level of EGFR ubiquitination, with wild type set to 1. Mean ± SD, $n = 3$; one-way ANOVA with Šídák's test against wild type. *$P < 0.05$.*
